# Efficacy and safety of onabotulinum toxin A injections in treating dysphagia in dystonia due to cricopharyngeal dysfunction - A randomized controlled study

**DOI:** 10.64898/2026.12.03.26369357

**Authors:** Sakoon Saggu, Soumya Jagannath Mahapatra, Mohammad Tabish, Ashish Datt Upadhyay, Rajendra Kumar Behera, Aparna Wagle Shukla, Deepa Dash, Animesh Das, Govind Makharia, Pramod Garg, Manjari Tripathi, Achal Kumar Srivastava, Roopa Rajan, MR Divya, Mritunjay Kumar, Vikas Dhikav, Rupinder Singh Dhaliwal, Kanika Vasudeva, Meenakshi Sharma, Arunmozhimaran Elavarasi

**Author notes:** **Corresponding author:** Dr. Arunmozhimaran Elavarasi Address: Department of Neurology, All India Institute of Medical Sciences, New Delhi, India.

## Abstract

**Background:** Cricopharyngeal dysfunction (CPD) is an under-recognized cause of dysphagia in central nervous system disorders, leading to weight loss, aspiration pneumonia, and poor quality of life. Although botulinum toxin A (BoNT/A) has shown promise in reported cases, randomized controlled trial evidence is lacking. This study aims to address this evidence gap.

**Methods:** We conducted a randomised, quadruple-masked, placebo-controlled, parallel-group trial at a tertiary hospital in India. Patients with dystonia-associated CPD confirmed by videofluoroscopic swallowing study and flexible endoscopic evaluation of swallowing were randomly assigned (1:1) to receive BoNT-A (50 units) or placebo (normal saline) injected into the cricopharyngeus under endoscopic visualisation. Primary outcome were patient-reported self-assessment and general clinical assessment at 3 weeks after injection.

**Findings:** Between 11 August 2023 and 15 August 2026, 44 participants were screened and 23 randomised to placebo (n=13) or BoNT-A (n=10). At 3 weeks, 2 (15·4%) participants in the placebo group and 6 (60·0%) in the BoNT-A group reached the primary outcome in self-assessed swallowing (Risk ratio [RR] 3·90, 95% CI 1·15-13·27; p=0·039), while improvement in clinical swallowing evaluation occurred in 3 (23·1%) placebo and 9 (90·0%) BoNT-A participants (RR 3·90, 95% CI 1·66-9·18; p=0·003). Secondary outcomes were summarised descriptively at 3 weeks. One BoNT-A participant developed transient vocal cord palsy.

**Interpretation:** BoNT-A recipients showed higher rates of swallowing improvement than placebo recipients at 3 weeks. These findings provide preliminary evidence of its potential efficacy and support the need for larger, adequately powered trials to confirm efficacy and further characterise treatment safety and durability.

**Funding:** Indian Council of Medical Research (ICMR) [Proposal ID/ IRIS ID: 5/4-5/3/30/Ad-hoc/Neuro/2022-NCD-I]

## Introduction

Swallowing is a neurologically coordinated process that requires precisely timed, sequential, and overlapping contractions of craniofacial, pharyngeal, and laryngeal muscles.^1^ The cricopharyngeus muscle (CPM) forms the upper esophageal sphincter (UES). At rest, the CPM stays tonically contracted. This keeps the UES closed and prevents reflux of esophageal and gastric contents into the hypopharynx.^2^ During the pharyngeal phase, the UES transiently relaxes. At the same time, the larynx is displaced in the anterocephalad direction by suprahyoid muscle contraction, resulting in active opening of the UES and permitting bolus transit from the hypopharynx into the esophagus.^3,4^

In generalized or segmental dystonia, the CPM may be dystonic and fail to relax, producing cricopharyngeal dysfunction (CPD). In CPD, pharyngeal contraction and laryngeal elevation are intact, but UES relaxation is impaired.^8^ A relatively recently described entity is isolated dysphagia due to focal dystonia of the CPM, first reported by Samal et al.^9^ CPD manifests as pharyngo-esophageal dysphagia ^10,11^ with hypopharyngeal residue, aspiration, and, in severe cases, the need for nasogastric tube feeding.^12^ Two interventional approaches to CPD have been described in the literature: surgical cricopharyngeal myotomy^10^ and chemodenervation^12^ by injection of onabotulinum toxin (BoNT-A) into the CPM.^13^ The latter was first reported by Schneider et al. in 1994 and offers advantages of being endoscopic, minimally invasive, and reversible.^14^ Over 100 patients have since been treated across multiple case series, with reported improvement rates ranging from 43% to 100%.^11,15^ However, these series were heterogeneous in patient selection, lacked standardized inclusion and exclusion criteria, used varying doses (4 to 120 units), and uniformly lacked a control group.^16,17^ A Cochrane systematic review by Regan et al.^18^ (2014) identified 29 publications but found no randomized controlled trials, concluding that there is insufficient evidence to make definitive recommendations. Dysphagia is a well-known side effect of botulinum toxin injections in dystonia.^5,6^ However, dysphagia may also be a primary feature of dystonia, without any botulinum toxin exposure,^7^ the efficacy and safety of BoNT-A specifically for dystonia-related CPD remain inadequately established. Given the lack of randomized evidence for CPD, we conducted this trial to assess the efficacy and safety of onabotulinumtoxinA (Botox, Allergan, Irvine, CA, USA) versus placebo in improving swallowing function in patients with CPD secondary to dystonia of the upper esophageal sphincter.

## Methods

### Study design

This investigator-initiated study was a single-centre, randomized, quadruple-masked, placebo-controlled, parallel-group superiority trial with a 1:1 allocation ratio, conducted at a tertiary hospital setting in India. The study protocol was approved by the Institute Ethics Committee.^19^ The trial was registered with ClinicalTrials.gov (NCT04695600) on 05 January, 2021.

### Participants

Participants were recruited consecutively from the outpatient and inpatient services at a tertiary hospital in India, between August 2023 and August 2026. Participant recruitment was restricted to patients with dystonia-related CPD. Eligible participants were aged ≥14 years, had a modified Rankin score of three or less(no significant disability to moderate disability), and had CPD confirmed by multimodal swallowing assessment with videofluoroscopy and flexible endoscopic evaluation of swallowing, demonstrating impaired cricopharyngeal relaxation with preserved pharyngeal strength and anterocephalad laryngeal movement. Participants provided written informed consent and agreed to scheduled follow-up. Exclusion criteria were peripheral neuromuscular disease or amyotrophic lateral sclerosis; allergy to botulinum neurotoxin or its excipients; botulinum toxin treatment within 12 weeks; known botulinum neurotoxin A antibodies; previous cricopharyngeal myotomy or cervical muscle denervation; dysphagia from causes other than CPD; pregnancy or lactation or inadequate contraception; and inability or unwillingness to provide informed consent.

### Randomization and Masking

Participants were randomly assigned 1:1 to BoNT-A or placebo using computer-generated permuted blocks of variable size. Allocation was concealed in sequentially numbered, opaque, sealed envelopes prepared and stored by an independent statistician. Investigators enrolling participants had no access to the sequence. An independent team member prepared the assigned intervention in identical syringes and provided it to the injecting clinician.

The participants, injecting clinicians (two therapeutic endoscopists), outcome assessors, and statistician conducting the analyses were masked to treatment allocation. One unmasked study team member prepared the syringes according to the assigned treatment allocation and was not involved in intervention administration or outcome assessment. The syringes were indistinguishable in appearance, and both interventions were administered using the same injection technique under direct endoscopic visualisation, thereby maintaining masking during the procedure. Two therapeutic endoscopist (SJM and MT) with expertise in BoNT-A injection performed all the procedures. Outcome assessors were not involved in intervention administration and had no access to treatment allocation. The statistician conducting the analysis received coded treatment groups and remained masked until the prespecified analyses were completed. No formal assessment of the success of masking was performed.

### Procedures

All participants underwent standardized multimodal swallowing assessment before intervention, including clinical swallowing assessment, videofluoroscopic swallowing study (VFSS), and flexible endoscopic evaluation of swallowing (FEES).^20^ Participants were eligible for randomization when these investigations demonstrated impaired cricopharyngeal relaxation with adequate pharyngeal strength and preserved anterocephalad laryngeal movement. Those in the intervention group received 50 units of BoNT-A, diluted with preservative-free normal saline to a total volume of 2 mL. Under intravenous sedation (Fentanyl Citrate and Propofol), an upper gastrointestinal endoscope (ELVIS X1, Olympus) was introduced to identify the CPM, and a 23-gauge endoscopic injection needle was used to administer 12·5 units in 0·5 mL into each of four quadrants of the upper esophageal sphincter corresponding to CPM. Post procedure patients were monitored for 6-8 hours for any untowards adverse event. In case of absence of adverse events the patients were discharged from the day care facility. FEES and endoscopic interventions were performed by a gastroenterologist, with other diagnostic assessments and participant recruitment coordinated by respective specialists (neurologist, radiologist, and research team), and preoperative and post-procedure care were identical in both groups.

Participants were assessed at 3 weeks and 3 months after injection. Following the procedure, participants received standard post-procedural care and were observed in the hospital for approximately 6-8 hours for monitoring. Any reported symptoms or adverse events were assessed by the study team and managed or referred for appropriate clinical care when indicated. At each follow-up visit, participants underwent the swallowing and safety assessments.

### Outcomes

The primary outcome was patient-reported: the proportion of participants achieving moderate-to-significant improvement in swallowing function, assessed using the patient global impression of change (PGIC)^21^ at 3 weeks after injection. The PGIC is a 7-point, patient-reported swallowing item (significantly improved, moderately improved, mildly improved, unchanged, mildly worse, moderately worse or significantly worse).

Clinical swallowing function was additionally assessed by a blinded assessor using a modified, 3-point clinician global impression of improvement (CGI-I)^22^ rated at 3 weeks as improved, no change, or worse based on clinical signs (coughing, choking, aspiration and hyolaryngeal elevation) during swallowing and the time required to swallow a standardized bolus, compared with baseline. The primary analysis was based on the intention-to-treat population.

Secondary outcomes included descriptive assessment of VFSS and FEES at baseline, 3 weeks, and 3 months after injection. VFSS and FEES parameters are defined in detail in our previously published methodology paper.^20^ VFSS outcomes included pharyngoesophageal segment opening size and duration, laryngo-hyoid approximation, oropharyngeal transit time, hypopharyngeal transit time, pharyngeal diameter at the level of the cricopharyngeus, and pharyngeal constriction ratio. FEES outcomes included pooling of secretions at the vallecula and the result of the pharyngeal squeeze maneuver. The 3-month assessment also provided follow-up for persistence of efficacy in swallowing parameters and safety.

Harms were assessed systematically from the time of intervention through 3 months after injection. The safety outcomes were the proportion of participants experiencing treatment-emergent adverse events, including bleeding, worsening dysphagia, vocal cord palsy, and other untoward events. All adverse events were documented, assessed for severity and relationship to the study intervention, and followed until resolution or the end of the study follow-up period. Outcome assessments were performed by investigators masked to treatment allocation.

### Statistical Analysis

Data were collected and managed using REDCap (Research Electronic Data Capture), a secure, web-based application designed to support data capture for research studies. The REDCap platform used in this study was hosted by the All India Institute of Medical Sciences (AIIMS), New Delhi, India. Data were exported and cleaned using Microsoft Excel. Statistical analyses were performed using Stata version 19 (StataCorp LLC, College Station, TX, USA).

Details regarding the sample size calculation and power analysis are provided in the Supplemental File 1 (Statistical Analysis Plan). Continuous variables were assessed using the t-test. Normally distributed variables are presented as mean ± standard deviation (SD) and were compared between groups using the independent-samples Student’s t-test. Non-normally distributed variables are presented as median (interquartile range [IQR]) and were compared using the Mann-Whitney U test.

Descriptive statistics, including frequencies and percentages, were used to describe categorical variables. Between-group comparisons were performed using Fisher’s exact test, as appropriate, depending on expected cell frequencies.

For the primary binary outcomes, treatment effects were expressed as relative effect measures reported as risk ratios (RRs) with corresponding 95% CIs. A two-sided P value <0.05 was considered statistically significant. For categorical outcomes, the analysis metric was the proportion of participants meeting the prespecified definition of improvement at each timepoint; continuous instrumental swallowing measures were analyzed as between-group differences in the measured parameter. Missing data were not imputed; analyses were performed using available data for each outcome and timepoint.

## Results

Between 11 August, 2023 and 15 August, 2026, 44 participants with CPD in dystonia were screened for eligibility. Of these, 21 participants were excluded before randomization because they did not meet the eligibility criteria or declined to provide informed consent. (Figure 1: Trial profile) 23 participants were enrolled and randomly assigned to receive BoNT-A (n=10) or placebo (n=13). Recruitment was discontinued before the prespecified target enrollment because study funding was discontinued by the funder. All randomized participants received the allocated intervention, had the primary outcome assessed, and were included in the intention-to-treat analysis. (Figure 1)

**Figure 1:** Trial profile (CONSORT flow diagram of participant enrolment, randomisation, treatment allocation, follow-up, and intention-to-treat analysis.)

Baseline demographic, clinical, VFSS, and FEES characteristics are summarized in Table 1. Segmental dystonia was the most common diagnosis in both groups, occurring in 61.5% (8/13) participants in the placebo group and 70·0% (7/10) participants in the BoNT-A group. Baseline dysphagia characteristics and instrumental swallowing parameters were generally comparable between the treatment groups (Table 2).

**Table 1:** Baseline characteristics of the intention-to-treat population.

| **Variable** | **Botulinum toxin arm (n=10)** | **Placebo arm (n=13)** |
|---|---|---|
| **Age (years), mean± SD** | 46.3 ± 11.6 | 37.5± 14.3 |
| **Gender, male (n%)** | 5 (50.0%) | 10 (76.9%) |
| **Primary Diagnosis** |  |  |
| • **Segmental dystonia** | 7 (70.0) | 8 (61.5) |
| • **Generalized dystonia** | 1 (10.0) | 4 (30.8) |
| • **Focal dystonia** | 1 (10.0) | 1 (7.7) |
| • **Dystonic tics (Segmental dystonia with tics)** | 1 (10.0) | 0 |
| **Duration of dystonia (y), median (IQR)** | 5.5 (1-10) | 4 (1-8) |
| **Duration of Dysphagia (months), median (IQR)** | 8.5 (5-36) | 9 (6-24) |
| **Dysphagia type(solid/liquid)** |  |  |
| • **Solid only** | 3 (30.0) | 3 (23.08) |
| • **Liquid only** | 0 | 0 |
| • **Both solid and liquid** | 7 (70.0) | 10 (76.92) |
| **Time to swallow, seconds median (IQR)** | 37 (29-41) | 38 (28-46) |

**Data are mean ± SD, median (IQR), or n (%). The intention-to-treat population included all randomized participants.**
**Time to swallow: Time taken in seconds to swallow a standardized biscuit**
**VFSS = videofluoroscopic swallowing study. FEES = flexible endoscopic evaluation of swallowing. PES = pharyngoesophageal segment. IQR = interquartile range. SD = standard deviation.**

**Table 2:** Videofluoroscopic and endoscopic parameters at baseline.

| **Parameters** | **Botulinum toxin n=10** | **Placebo arm n=13** |
|---|---|---|
| **VFSS (liquid)** |  |  |
| • **PES opening size (mm)** | 9.47 ± 4.41 | 8.51 ± 2.56 |
| • **PES opening duration (s)** | 0.78 ± 0.31 | 0.60 ± 0.29 |
| • **Laryngo-hyoid approximation (mm)** | 12.74 ± 9.24 | 8.11 ± 4.99 |
| • **Oropharyngeal transit time (s)** | 7.64 ± 15.83 | 0.36 ± 0.19 |
| • **Diameter of pharynx (mm)** | 9.05 ± 4.04 | 8.94 ± 2.32 |
| • **Hypopharyngeal transit time (s)** | 2.23 ± 4.77 | 1.56 ± 1.99 |
| • **Pharyngeal constriction ratio** | 0.24 ± 0.35 | 0.11 ± 0.13 |
| **VFSS (solid)** |  |  |
| • **PES opening size (mm)** | 10.70 ± 4.45 | 11.39 ± 2.57 |
| • **PES opening duration (s)** | 0.68 ± 0.32 | 0.86 ± 0.74 |
| • **Laryngo-hyoid approximation (mm)** | 13.72 ± 8.11 | 9.82 ± 4.64 |
| • **Oropharyngeal transit time (s)** | 1.67 ± 3.88 | 0.33 ± 0.27 |
| • **Diameter of pharynx (mm)** | 8.81 ± 3.23 | 10.36 ± 3.48 |
| • **Hypopharyngeal transit time (s)** | 2.53 ± 5.10 | 0.70 ± 0.42 |
| • **Pharyngeal constriction ratio** | 0.33 ± 0.40 | 0.07 ± 0.09 |
| **FEES findings** |  |  |
| • **Pooling in vallecula (Yes) (n%)** | 6 (60.0%) | 10 (76.9%) |
| • **Increased resistance (n%)** | 10 (100%) | 13 (100%) |
| • **Normal PSM (n%)** | 10 (100%) | 13 (100%) |

**Data are mean ± SD, median (IQR), or n (%). IQR = interquartile range. SD = standard deviation.**
**VFSS = videofluoroscopic swallowing study. FEES = flexible endoscopic evaluation of swallowing. PES = pharyngoesophageal segment. PSM: Pharyngeal squeeze maneuvre**

At 3 weeks, the primary outcome of moderate-to-significant improvement in swallowing self-assessment was reported by 60·0% (6/10) of participants in the BoNT-A group compared with 15·4% (2/13) in the placebo group (RR 3·90, 95% CI 1·15-13·27; p=0·039; Table 3). Improvement in CGI-I was observed in 90·0% (9/10) of the BoNT-A group compared with 23·1% (3/13) of the placebo group (RR 3·90, 95% CI 1·66-9·18; p=0·003). One participant in the BoNT-A group developed an adverse event (transient vocal cord palsy) 3 days after the injection; this participant had significant improvement in swallowing function at three weeks and remained included in the primary efficacy outcome. The vocal cord palsy was unilateral manifesting as hoarseness of voice. It improved spontaneously in next few weeks. However, the patient was not subjected to videofluoroscopy and refused follow-up endoscopy. Consequently, 16 participants (placebo, n=8; BoNT-A, n=8) completed the 3-week VFSS assessment, and 18 participants (placebo, n=9; BoNT-A, n=9) completed the 3-week FEES assessment (Supplemental Table 1). There were no significant differences in the VFSS parameters between groups. At 3 weeks, among the 18 participants with evaluable FEES assessments (Supplemental Table 2), pooling of secretions in the vallecula was present in 44.4% (4/9) participants in the placebo group compared with none of the 9 participants in the BoNT-A group. Increased resistance to passage of the endoscope ahead of the UES was observed in 88.9% (8/9) participants in the placebo group and 28.6% (2/7) participants in the BoNT-A group (p=0.035). A normal pharyngeal squeeze maneuver was observed in all participants with evaluable assessments in both groups (9 [100%] in each group).

**Table 3:**
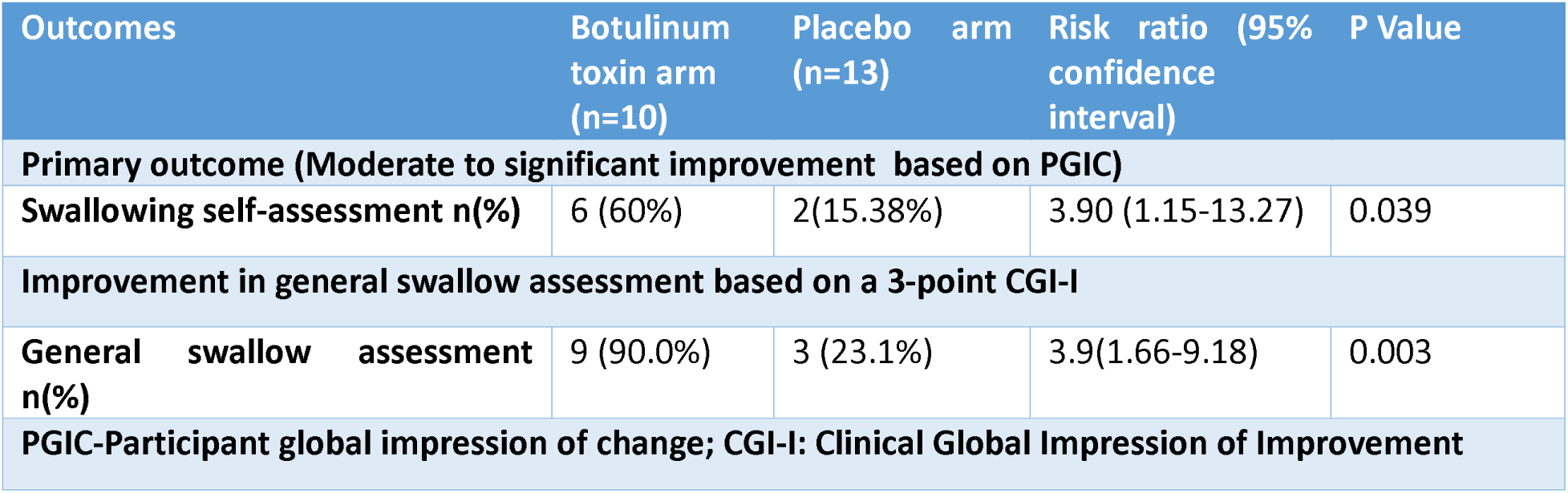
Outcomes.

At 3 months, moderate-to-significant improvement in swallowing self-assessment was reported by 50% (5/10) of participants in the BoNT-A group compared with 16.7% (2/12) in the placebo group (RR 3.00, 95% CI 0.80-11.21; p=0.171). Improvement in clinician-rated general swallowing function was observed in 90% (9/10) participants in the BoNT-A group compared with 25% (3/12) in the placebo group (RR 3.60, 95% CI 1.55-8.36; p=0.004), suggesting persistent effects at 3 months. VFSS assessments were available for five participants in the BoNT-A group and one in the placebo group; findings are presented in Supplemental Table 3. Among participants with evaluable FEES assessments, vallecular pooling was present in 16·7% (1/6) of the BoNT-A group compared with 25·0% (1/4) of the placebo group, whereas increased resistance was present in 33·3% (2/6) and 50·0% (2/4), respectively (Supplemental Table 4).

There were no statistically significant differences in VFSS parameters at 3 weeks. At approximately 4 months after injection, 5 participants contacted the clinic requesting repeat BoNT-A injections. No deaths or other serious adverse events were reported during the study period.

## Discussion

Current evidence supporting the potential efficacy of targeted CPM chemodenervation in patients with CPD is based predominantly on case reports, case series, and uncontrolled observational studies, with systematic reviews identifying a paucity of randomized evidence.^23,24^ Our trial addresses this evidence gap by providing randomized, placebo-controlled evidence on the efficacy and safety of targeted BoNT-A injection in CPD, demonstrating greater improvement in swallowing function with targeted cricopharyngeal injection than with placebo at 3 weeks. Moderate-to-significant improvement in swallowing self-assessment occurred in 60% of participants receiving BoNT-A compared with 15% receiving placebo, and improvement in the general clinical swallowing assessment occurred in 90% compared with 23%, respectively. These findings suggest that carefully selected patients with CPD may benefit from targeted cricopharyngeal BoNT-A injection, particularly when impaired cricopharyngeal relaxation is a major contributor to dysphagia consistent with this clinical response, three participants who received BoNT-A reported substantial improvement during the trial and subsequently requested further botulinum toxin treatment after study completion.

A strength of this study was its randomized, quadruple-masked, placebo-controlled design, which reduces the influence of spontaneous fluctuation in swallowing symptoms, expectation effects, and other sources of bias inherent to previous uncontrolled studies. The use of a predefined multimodal diagnostic framework provided a systematic approach to identifying CPD and selecting participants for targeted treatment. The intervention was also standardized, with a fixed 50-unit dose of BoNT-A distributed equally across four quadrants of the CPM using a predefined endoscopic injection technique. The 50-unit dose of BoNT-A was chosen based on its established safety and efficacy in prior literature and clinical studies evaluating cricopharyngeal muscle interventions.^25^

Earlier reports included patients with different neurological disorders and varying definitions of CPD, and used different BoNT-A doses, injection approaches, anatomical targets, and outcome measures. Reported doses have varied substantially, and the absence of control groups makes it difficult to distinguish treatment effects from spontaneous fluctuation, placebo effects, or changes in swallowing behaviour. In contrast, this approach improves procedural reproducibility and provides a practical framework that can be evaluated in future multicentre studies. The use of both patient-reported and clinical swallowing outcomes also allowed assessment of treatment response from complementary clinical perspectives.

Our study has several limitations. First, recruitment was substantially lower than the prespecified sample size, resulting in limited statistical power and imprecision in the estimated treatment effects. Nevertheless, despite the wide confidence intervals reflecting uncertainty regarding the precise magnitude of the benefit, the observed effects remained statistically significant, yielding a risk ratio of 3·90 (95% CI 1·15-13·27) for the primary outcome and 3·90 (1·66-9·18) for the secondary outcome. The findings should therefore be considered preliminary randomized evidence of efficacy rather than definitive evidence establishing the exact size of the treatment effect.

Second, the single-centre design and the requirement for specialized multimodal assessment may limit the external validity of the findings. Participants were selected using VFSS and FEES to identify a specific physiological phenotype of CPD, and these investigations may not be readily available in all clinical settings. In addition, targeted cricopharyngeal BoNT-A injection requires an endoscopist with appropriate procedural expertise and accurate anatomical targeting. The extent to which the diagnostic and procedural requirements used in this trial can be reproduced in centres with different levels of expertise and resources remains uncertain. The study did not assess treatment costs or procedural feasibility; therefore, cost-effectiveness and feasibility of implementing this treatment strategy in routine clinical practice remain uncertain.

Third, although multimodal assessment was an important strength of the study, not all participants completed the 3-week VFSS and FEES assessments, resulting in smaller evaluable populations for these instrumental outcomes. This reduced the precision of estimates of physiological treatment response and may have introduced bias if completion of instrumental assessments was related to treatment response or other participant characteristics. In addition, the primary clinical outcomes included a patient-reported swallowing assessment, which is clinically meaningful but may be influenced by subjective perception despite masking. The concordant improvement observed in the general clinical swallowing assessment provides supportive evidence of clinical benefit. However, larger studies incorporating complete objective instrumental follow-up are needed to confirm the physiological basis and durability of the observed improvement.

An interesting dissociation emerged between the two instrumental outcomes. VFSS parameters showed no significant between-group differences at either 3 weeks or 3 months. FEES, in contrast, showed a significant reduction in resistance to passage of the endoscope past the upper oesophageal sphincter in the BoNT-A group at 3 weeks (p=0.035). Vallecular pooling on FEES was also numerically lower with BoNT-A, though this difference did not reach significance.

Two factors may explain this dissociation. First, FEES-based resistance to endoscope passage may capture cricopharyngeal tone more directly than VFSS-derived kinematic measures. VFSS depends on a single swallow attempt and is inherently more variable. Second, the evaluable VFSS sample was smaller than the FEES sample, and fell further by 3 months to five BoNT-A and one placebo participant. This limited statistical power to detect a treatment effect on VFSS.

These findings suggest that FEES-based measures of sphincter resistance may be a more sensitive early physiological marker of treatment response to targeted cricopharyngeal BoNT-A injection than VFSS. Future trials should consider a FEES-derived resistance measure as a co-primary instrumental outcome. They should also ensure adequately powered, complete VFSS follow-up before drawing firm conclusions about its apparent lack of sensitivity in this study.

Fourth, although the trial was quadruple-masked, the success of masking was not formally assessed. Therefore, the extent to which treatment allocation remained indistinguishable to participants or study personnel cannot be quantified. Finally, the trial was not designed to compare BoNT-A with other potential treatments, such as cricopharyngeal myotomy or swallowing rehabilitation. Myotomy may provide a more durable reduction in cricopharyngeal resistance^17,24,26^ but is invasive and irreversible, whereas BoNT-A is minimally invasive, temporary, and potentially repeatable.^27^ The 3-month follow-up also limits conclusions regarding the durability of treatment benefit, the optimal timing of repeat injections, and the longer-term outcomes of repeated treatment. Notably, several participants independently contacted the clinic requesting repeat BoNT-A injections at approximately 4 months after their initial treatment. This timing is consistent with the expected duration of BoNT-A chemodenervation. It also aligns with the numerical decline in self-assessed swallowing improvement between 3 weeks and 3 months. Together, these observations suggest a practical re-injection interval of around 4 months, which should be tested directly in future trials of repeated dosing.

The small sample size and occurrence of a single adverse event do not allow reliable estimation of the adverse-event profile or comparative safety of BoNT-A. Larger, adequately powered studies are warranted to characterise uncommon adverse events and determine whether treatment-related risks vary according to dose, injection technique, or anatomical targeting.

Future multicentre randomized trials with larger sample sizes should validate these findings and assess the reproducibility of the diagnostic framework across different clinical settings. Studies should incorporate standardized VFSS and FEES together with objective measures of cricopharyngeal relaxation and bolus transit and clinically meaningful patient-reported outcomes. Comparative trials of BoNT-A, cricopharyngeal myotomy, and swallowing rehabilitation are needed to define treatment pathways for different physiological phenotypes of CPD. The impact of treatment durability (averaging 3 months) on re-injection intervals of procedural requirements, healthcare costs, and cost-effectiveness will also be important for determining the broader clinical applicability of targeted BoNT-A treatment.

## Contributors

AE conceived and designed the study and supervised the trial. AE, MT, AKS, RR, DMR, and AD contributed to participant recruitment, clinical assessment, and participant management. SJM, MT, GM, and PG performed the endoscopic procedures and contributed to the gastroenterology assessments. RKB performed the videofluoroscopic swallowing study assessments. MK supervised anesthesia management during the intervention procedures. ADU contributed to the statistical analysis plan and statistical interpretation. SS coordinated trial procedures, performed participant randomization according to the allocation sequence, prepared the study intervention, maintained the randomization log, managed the study database, and drafted the first version of the manuscript. RSD, MS, KV, and VD contributed to study oversight and critically reviewed the manuscript for important intellectual content. AWS also critically reviewed the manuscript for important intellectual content. DD provided strategic input in study management and analysis and reviewed and critiqued the manuscript. AE and SS directly accessed and verified the underlying data reported in the manuscript. All authors had full access to all study data except the treatment allocation, contributed to data interpretation, critically reviewed the manuscript, approved the final version, and accepted responsibility for the decision to submit the manuscript for publication.

## Supporting information

Standard Analysis Plan

## Data Availability

All data produced in the present study are available upon reasonable request to the authors

## Data sharing

De-identified individual participant data underlying the results reported in this Article, together with the study protocol and statistical analysis plan, will be made available beginning with publication and ending 5 years after publication, upon reasonable request to the corresponding author. Requests will require approval by the corresponding author, the principal investigator, and the Institutional Ethics Committee of the All India Institute of Medical Sciences, New Delhi. Data will be shared following execution of an appropriate data access agreement and in accordance with institutional and ethical requirements. The statistical code and data dictionary will be made available upon reasonable request.

## Acknowledgments

This study was supported by the Indian Council of Medical Research (ICMR), Government of India (IRIS ID: 5/4-5/3/30/Ad-hoc/Neuro/2022-NCD-I). The authors thank Dr. Hemchand Sati, Department of Biostatistics, AIIMS New Delhi, for preparing the randomization sequence and sealed opaque envelopes. The authors also acknowledge Mr. Mohit for project technical support, including participant scheduling, logistics, and coordination of study investigations. The authors thank the Research Section and the Department of Neurology, AIIMS New Delhi, for administrative and institutional support, and all study participants for their valuable contribution to this trial. No medical writer was involved in the preparation of this manuscript. AI-assisted technology was used to improve language and grammar during manuscript preparation; all scientific content, interpretation, and final editorial decisions were made by the authors.

