## Supplementary material for "Efficacy and safety of onabotulinum toxin A injections in treating dysphagia in dystonia due to cricopharyngeal dysfunction - A randomized controlled study": Standard Analysis Plan

### Study on Efficacy and Safety of OnabotulinumtoxinA Injections in the Upper Esophageal Sphincter for the Treatment of Neurogenic Cricopharyngeal Dysfunction

### Statistical Analysis Plan

### Principal Investigator

Dr. Arunmozhimaran Elavarasi

Department of Neurology, All India Institute of Medical Sciences, New Delhi, India

Version V3.0

**Study Title:** Efficacy and Safety of OnabotulinumtoxinA Injections in the Upper Esophageal Sphincter for the Treatment of Neurogenic Cricopharyngeal Dysfunction: A Randomized, Quadruple-Masked, Placebo-Controlled Trial

**Trial Registration**

ClinicalTrials.gov identifier: NCT04695600

URL: <https://clinicaltrials.gov/study/NCT04695600>.

**Center:** Single Tertiary center study

**Study Design**

The strategy study is a single-centre, randomized, placebo-controlled trial conducted at AIIMS, New Delhi. The study design and reporting adhere to the Standard Protocol Items: Recommendations for Interventional Trials (SPIRIT) 2013 guidelines. Participants will be randomly assigned in a 1:1 ratio to receive either onabotulinumtoxinA (BoNT-A) or placebo (normal saline). Participants, the injecting clinician (endoscopist), outcome assessors, and statistician conducting the analyses will remain masked to treatment allocation.

**Inclusion Criteria**

Patients ≥14 years,of all sex with dystonia-related cricopharyngeal dysfunction confirmed by multimodal swallowing assessment, mRS ≤3, willing to provide informed consent and comply with follow-up, and no major neurological or systemic medical condition reducing life expectancy to less than 1 year.

**Study Objectives**

Primary Objective: To compare the proportion of patients who have moderate to significant improvement in swallowing function on self-assessment and clinical swallowing assessment at 3 weeks post injection amongst those who received intervention and those who received placebo.

Secondary Objectives: To compare the proportion of patients with improvement in swallowing-related parameters on video fluoroscopy, flexible endoscopic evaluation of swallowing at 3 weeks and 3 months post-injection between the Botox group and placebo group.

To compare the proportion of patients with worsening of dysphagia, vocal cord palsy, and other adverse effects up to 3 months post-injection

**Safety outcomes**

Safety will be assessed by documenting the occurrence, severity, duration, and management of adverse events, including worsening of dysphagia, bleeding, vocal cord palsy, and other treatment-related complications, during the 3-month follow-up period.

**Analysis Populations**

All analyses will be done on the intention-to-treat (ITT) population comprising all randomized participants, analyzed according to their assigned treatment groups.

**Study Outcomes**

The co-primary outcomes will be analysed using (1) swallowing self-assessment and (2) clinical swallowing evaluation at 3 weeks. Both outcomes must demonstrate statistically significant between-group differences for the study to be considered positive. Secondary outcomes include changes in videofluoroscopic swallowing study (VFSS) and fiberoptic endoscopic evaluation of swallowing (FEES) parameters, along with treatment-related adverse events.

**Method of randomization**

Participants will be randomly allocated in a 1:1 ratio to the BoNT-A or placebo group using permuted block randomization with variable block sizes to ensure concealing.

**Sample size calculation**

The primary outcome is the proportion of participants achieving moderate to significant improvement at three weeks. Based on published case series, improvement in the placebo arm is estimated at 20% and in the BoNT/A arm at 50%, giving an estimated risk difference of 30 percentage points. Using a two-sided alpha of 0.05 and 90% power, 42 participants per arm are required. Accounting for an estimated 15% loss to follow-up, the target sample size is 100 participants (50 per arm).

**General statistical principles**

Continuous variables will be summarized as mean (standard deviation) or median (interquartile range), as appropriate. Categorical variables will be presented as frequencies and percentages. Between-group comparisons will be performed using the independent-samples t test or Mann–Whitney U test for continuous variables and the chi-square test or Fisher exact test for categorical variables, as appropriate. Changes in baseline between continuous variables will be compared using paired t test or Wilcoxon signed rank test wherever applicable.

Treatment effects for categorical efficacy outcomes will be expressed as relative risks (RRs) with 95% confidence intervals (CIs). VFSS and FEES findings will be summarized descriptively. Adverse events will be reported as frequencies and percentages. No subgroup analyses are planned. All analyses will be performed using Stata (StataCorp, College Station, TX, USA) with a two-sided significance level of 5%.

**Missing Data and Interim Analysis**

Analyses will be based on available outcome data. Tipping point analysis is planned in case of missing primary outcome data. No imputation will be done for the outcome variables. No interim efficacy analysis is planned.

**Deviations from the protocol and statistical analysis plan in the present report**

The original protocol planned to enroll 100 participants (50 per group), based on a calculated sample size of 42 participants per group to detect an anticipated 30% absolute difference in the primary outcome, with 90% power and a two-sided alpha level of 5%. However, recruitment was discontinued before the planned sample size was achieved because of funding limitations. Consequently, the study findings were based on a substantially smaller sample than originally planned.

The statistical analyses were broadly conducted in accordance with the statistical methods outlined in the original protocol. However, some modifications were made in the present report. First, risk ratios (RRs) with corresponding 95% confidence intervals (CIs) were reported to quantify between-group differences in the primary binary outcomes, in addition to the planned comparisons of proportions using chi-square or Fisher exact tests. Second, the Mann-Whitney U test was used for between-group comparisons of non-normally distributed continuous variables, as appropriate. Third, VFSS and FEES parameters were summarized descriptively rather than subjected to comparative between-group or pre-post statistical testing. Finally, analyses were based on available data for each outcome and timepoint, without imputation of missing values. No adjustment for multiple comparisons was performed for secondary outcomes; these findings should therefore be interpreted as exploratory.
