## Supplementary Tables for "Efficacy and safety of onabotulinum toxin A injections in treating dysphagia in dystonia due to cricopharyngeal dysfunction - A randomized controlled study"

### SUPPLEMENTAL MATERIAL

Article Title: Botulinum toxin in treating dysphagia due to cricopharyngeal dysfunction - A randomized controlled study

#### **Legend**

Supplemental Table 1. Videofluoroscopic Swallowing Study (VFSS) Outcomes at 3-Week Follow-up

Supplemental Table 2. Endoscopic Outcomes at 3-Week Follow-up

Supplemental Table 3. Videofluoroscopic Swallowing Study (VFSS) Outcomes at 3-Month Follow-up

Supplemental Table 4. Endoscopic Outcomes at 3-Month Follow-up

Supplemental Table 5. Clinical Outcomes at 3-Month Follow-up

Supplemental Table 1: Videofluoroscopic outcomes at 3-week follow-up

| Parameter | Botulinum toxin arm (n=8) | Placebo arm (n=8), | P value |
| --- | --- | --- | --- |
| VFSS (Liquid Bolus) | | | |
| - PES opening size (mm) | 10.45 ± 3.16 | 9.95 ± 4.04 | 0.79 |
| - PES opening duration (s) | 0.60 ± 0.35 | 0.67 ± 0.43 | 0.72 |
| - Laryngo-hyoid approximation (mm) | 17.29 ± 5.72 | 16.61 ± 5.92 | 0.82 |
| - Oropharyngeal transit time (s) | 3.54 ± 7.18 | 3.13 ± 8.03 | 0.92 |
| - Diameter of pharynx (mm) | 8.92 ± 4.24 | 9.09 ± 6.09 | 0.95 |
| - Hypopharyngeal transit time (s) | 2.32 ± 4.49 | 1.47 ± 1.77 | 0.62 |
| - Pharyngeal constriction ratio | 0.34 ± 0.29 | 0.19 ± 0.24 | 0.27 |
| VFSS (Solid Bolus) | | | |
| - PES opening size (mm) | 11.35 ± 4.02 | 10.79 ± 2.75 | 0.56 |
| - PES opening duration (s) | 0.59 ± 0.34 | 1.19 ± 1.18 | 0.19 |
| - Laryngo-hyoid approximation (mm) | 10.89 ± 4.53 | 15.97 ± 10.02 | 0.21 |
| - Oropharyngeal transit time (s) | 2.32 ± 5.13 | 0.85 ± 1.33 | 0.45 |
| - Diameter of pharynx (mm) | 8.82 ± 4.47 | 10.25 ± 5.18 | 0.57 |
| - Hypopharyngeal transit time (s) | 2.44 ± 3.78 | 1.27 ± 1.40 | 0.43 |
| - Pharyngeal constriction ratio | 0.27 ± 0.28 | 0.13 ± 0.13 | 0.20 |
| Data are mean ± SD, median (IQR), or n (%). IQR = interquartile range. SD = standard deviation.  VFSS = videofluoroscopic swallowing study. FEES = flexible endoscopic evaluation of swallowing. PES = pharyngoesophageal segment. PSM: Pharyngeal squeeze maneuvre | | | |

Supplemental Table 2: Endoscopic outcomes at 3-week follow-up

| Parameter | Botulinum toxin arm  (N=8) | Placebo arm  (N=8) | P value |
| --- | --- | --- | --- |
| Pooling in vallecula (Yes) (n%) | 0 (0%) | 4 (44.4%) | 0.08 |
| Increased resistance (n%) | 2 (28.57) | 8 (88.89) | 0.035 |

Supplemental Table 3: VFSS outcomes at 3-month follow-up

| Parameter | Botulinum toxin arm (n=5) | Placebo arm (n=1) |
| --- | --- | --- |
| VFSS (Liquid Bolus) | | |
| - PES opening size (mm) | 10.41 ± 3.95 | 6.09 |
| - PES opening duration (s) | 0.70 ± 0.36 | 0.84 |
| - Laryngo-hyoid approximation (mm) | 13.8 ± 4.32 | 8 |
| - Oropharyngeal transit time (s) | 0.25 ± 0.26 | 0.42 |
| - Diameter of pharynx (mm) | 11.37 ± 2.89 | 10.16 |
| - Hypopharyngeal transit time (s) | 0.78 ± 0.56 | 0.67 |
| - Pharyngeal constriction ratio | 0.12 ± 0.16 | 0 |
| VFSS (Solid Bolus) | | |
| - PES opening size (mm) | 12.37 ± 2.7 | 7.89 |
| - PES opening duration (s) | 0.44 ± 0.23 | 0.67 |
| - Laryngo-hyoid approximation (mm) | 14.24 ± 5.62 | 10 |
| - Oropharyngeal transit time (s) | 0.23 ± 0.18 | 0.42 |
| - Diameter of pharynx (mm) | 12.54 ± 2.09 | 10.3 |
| - Hypopharyngeal transit time (s) | 1.33 ± 1.59 | 0.53 |
| - Pharyngeal constriction ratio | 0.13 ± 0.19 | 0 |
| Data are mean ± SD, median (IQR), or n (%). IQR = interquartile range. SD = standard deviation.  VFSS = videofluoroscopic swallowing study. FEES = flexible endoscopic evaluation of swallowing. PES = pharyngoesophageal segment. PSM: Pharyngeal squeeze maneuvre | | |

Supplemental Table 4: Endoscopic outcomes at 3-month follow-up

| Parameter | Botulinum toxin arm  (N=6) | Placebo arm  (N=4) | P value |
| --- | --- | --- | --- |
| Pooling in vallecula (Yes) (n%) | 1 (16.7%) | 1 (25.0%) | >0.99 |
| Increased resistance (n%) | 2 (33.3%) | 2 (50.0%) | >0.99 |

Supplemental Table 5: Clinical outcomes at 3 months follow-up

| Outcomes | Botulinum toxin arm  (n=10) | Placebo arm (n=12) | Risk ratio (95% confidence interval) | P Value |
| --- | --- | --- | --- | --- |
| Moderate to significant improvement based on PGIC | | | | |
| Swallowing self-assessment (n%) | 5 (50.00) | 2 (16.67) | 3 (0.80-11.21) | 0.171 |
| Improvement in general swallow assessment based on a 3-point CGI-I | | | | |
| General swallow assessment (n%) | 9 (90.00) | 3 (25.00) | 3.6 (1.55-8.36) | 0.004 |
| PGIC-Participant global impression of change; CGI-I: Clinical Global Impression of Improvement | | | | |
